# Precision-Based Sample Size Determination for Epidemiological Simulations

**DOI:** 10.64898/2026.12.01.26369317

**Authors:** Benjamin Panny, M. Amin Rahimian, Praveen Kumar, Harry Hochheiser

**Author notes:** Corresponding author: *Email address:* (Benjamin Panny).

## Abstract

Epidemiological simulation models require samples of outcome trajectories to characterize their behavior. However, modelers often choose trajectory counts heuristically without explicitly considering the precision required to estimate downstream quantities and distributions. We investigate two complementary approaches to precision-based sample size determination: adaptive stopping based on the sampling variability of downstream statistics and a priori sample size determination using distribution–free error bounds. We evaluated adaptive sample size determination for predictive quantiles using 11 models submitted to the influenza scenario modeling hub across three vaccination scenarios. Bootstrap quantile standard errors varied substantially across models, scenarios, horizons, and quantiles. Local quantile sparsity, quantile level, and trajectory count explained 91% of this variation, reflecting how local sparsity translates probability-scale uncertainty into outcome-scale quantile uncertainty. Adaptive stopping achieved median trajectory savings of 72.2% at an evaluated uncertainty tolerance of 7,500 (2.194 per 100,000) weekly incident hospitalizations across all horizons and monitored quantiles through 0.95. Ensembles constructed from stopped submissions generally agreed closely with full-submission ensembles. In a complementary simulation study, we used distribution–free CDF bounds to determine a priori sample sizes for precise estimation of multiple public health outcome distributions. Together, these approaches allow modelers to determine simulation sample sizes adaptively or a priori based on downstream precision requirements and intended reuse.

**Highlights:**

- Precision-based sample size determination adapts simulation effort to downstream scientific objectives.
- Quantile estimation precision varies substantially across influenza models and scenarios.
- Quantile level, sample size, and sparsity predict quantile precision.
- Adaptive sample size determination can achieve substantial trajectory savings while largely preserving downstream ensemble projections.
- Model-agnostic, a priori sample size determination bounds CDF estimation error for public health outcome distributions.

## 1. Introduction

Simulation is central to modern epidemiological modeling. Individual-based, agent-based, network, microsimulation, and other stochastic models generate samples of epidemic trajectories for different scientific purposes. A recent systematic review of 855 individual-based respiratory-pathogen studies categorized reported study aims as intervention impact assessment (43.6%), understanding epidemic spread (31.6%), theoretical advancement (10.9%), behavioral influence on spread (6.2%), other aims (4.2%), and forecasting (3.5%) (Mhade et al., 2026). These different study aims imply diverse requirements for the precision of estimated quantities from simulation outputs, leading to a natural question: how many simulated trajectories are needed for the intended downstream use?

Answering this question requires quantifying how precisely a sample of trajectories estimates features of a model–output distribution. This sampling uncertainty differs from data uncertainty, parameter uncertainty, structural uncertainty, process uncertainty, and scenario uncertainty, which shape the underlying distribution (D’Agostino McGowan et al., 2021; Briggs et al., 2012). Quantifying sampling uncertainty also differs from sensitivity analysis, which examines how variation in model inputs affects model outputs (Lu and Borgonovo, 2023).

Modelers can determine sample sizes according to the precision requirements of their downstream analyses, either adaptively from estimated sampling variability or a priori from theoretical guarantees (Chen and Kelton, 2006; Hoad et al., 2010; Morris et al., 2019). For a specified statistic, such as cumulative burden, peak timing, an exceedance probability, or a predictive quantile, modelers can assess the statistic’s sampling uncertainty. For broader distributional fidelity, simultaneous cumulative distribution function (CDF) confidence bands (Dvoretzky et al., 1956; Massart, 1990) provide uniform probability-error guarantees across outcomes and forecast horizons. For simulations supporting specific decisions, expected loss or value of information can also guide simulation effort (Jackson et al., 2022; Shea et al., 2014; Runge et al., 2024).

Collaborative modeling hubs provide a useful setting for studying this sampling problem for epidemiological simulations because their downstream quantities are explicitly defined (Reich et al., 2022). Participating modelers generate trajectories under common epidemiological scenarios for comparison and aggregation across models (Reich et al., 2022; Cramer et al., 2022; Borchering et al., 2023). Scenario modeling hubs (SMHs) commonly summarize these trajectories through predictive quantiles, CDFs, and multi-model ensembles, while retaining complete trajectories supports additional downstream analyses (Howerton et al., 2023; Loo et al., 2024; Sherratt et al., 2024).

In this study, we characterize differences in quantile estimation uncertainty across multiple influenza models, perform adaptive stopping based on quantile standard-error monitoring, and assess the resulting effects on multi-model ensembles. In a complementary simulation experiment, we demonstrate a priori sample size determination for precisely estimating distributions of public health outcomes such as cumulative hospitalizations, peak epidemic timing, and peak epidemic magnitude.

## 2. Methods

We examine one approach to uncertainty quantification and two complementary approaches to precision-based sample size determination, as summarized in Figure 1.

**Figure 1:**
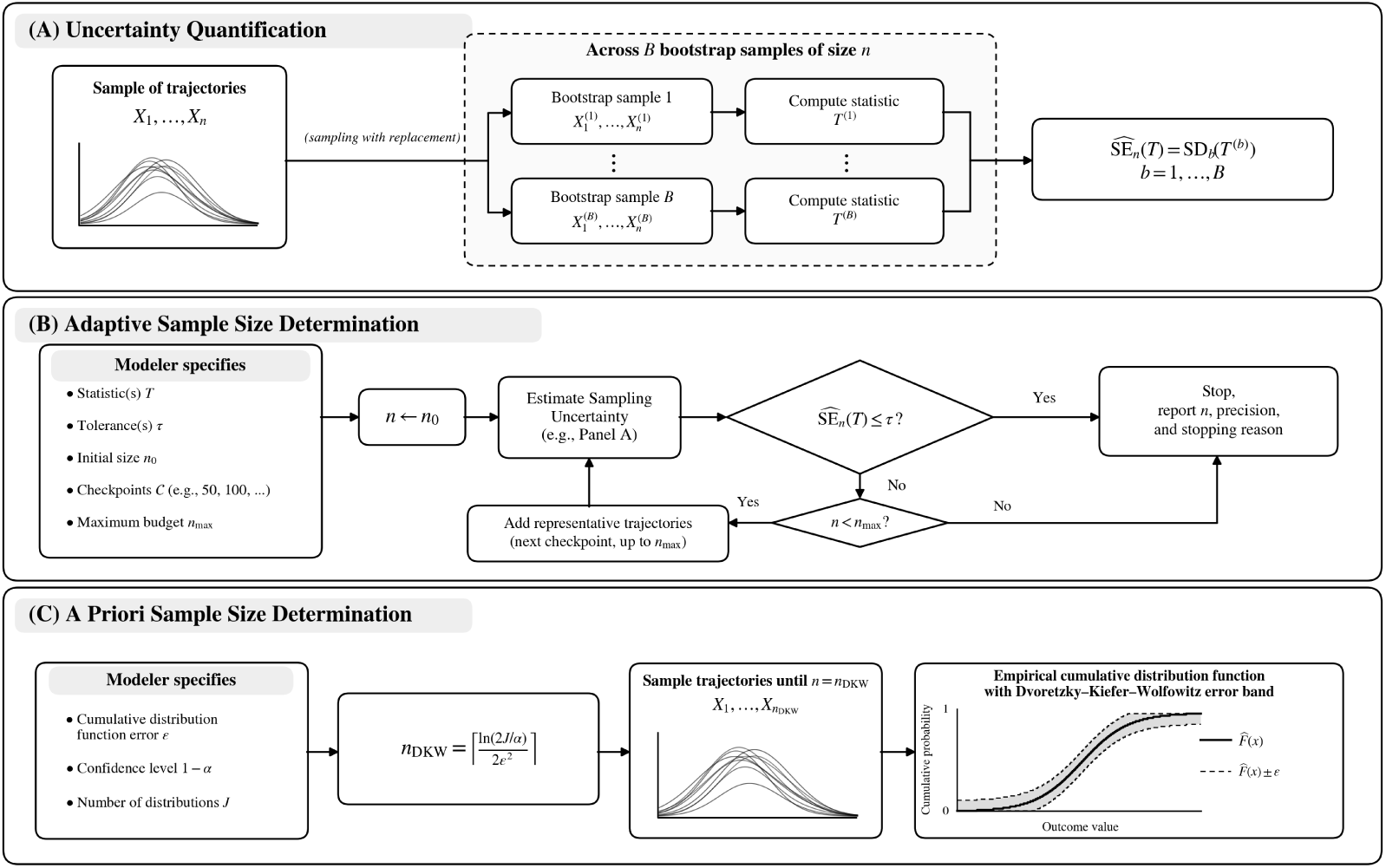
Workflow for uncertainty quantification and sample size determination. (A) Nonparametric bootstrap estimation of the standard error of a statistic *T* using *B* bootstrap samples. (B) Adaptive sample size determination by evaluating estimated standard error against a specified tolerance at successive checkpoints until the tolerance is met or the maximum trajectory budget is reached. (C) A priori sample size determination using the Dvoretzky–Kiefer–Wolfowitz (DKW) inequality to determine the number of trajectories required for a specified cumulative distribution function (CDF) error tolerance, confidence level, and number of distributions.

### 2.1. Influenza scenario modeling hub data

SMHs coordinate projections from multiple epidemiological models under common scenarios and projection targets, enabling comparison and aggregation across models (Runge et al., 2024; Loo et al., 2024). We analyzed the 2025-07-29 influenza SMH round (Scenario Modeling Hub, 2026), which examined three vaccination scenarios. Scenario A assumed business-as-usual vaccine coverage matching the 2023–24 influenza season. Scenario B assumed 35% lower vaccine coverage among people younger than 65 years. Scenario C assumed no influenza vaccination in any age group. For each scenario, our analysis included 11 influenza models that submitted trajectories projecting U.S. national, all-age incident hospitalizations for 43 weekly horizons.

The contributing models included deterministic and stochastic compartmental models, metapopulation and individual-based simulations, statistical time-series models, and hybrid approaches (see Code and Data Availability). Their submitted trajectories reflected different combinations of parameter and calibration uncertainty, process stochasticity, initial-condition variation, and spatial aggregation. The SMH documentation specified 300–600 trajectories per submission and required paired simulation parameters across vaccination scenarios (Scenario Modeling Hub, 2026). Although the documentation required pairing across scenarios, we analyzed each model–scenario combination independently. We used each combination’s available number of submitted trajectories, denoted *N_ms_* for model *m* and scenario *s*.

### 2.2. Quantifying quantile uncertainty in SMH models

We estimated the sampling uncertainty of predictive quantiles using a nonparametric trajectory bootstrap (Figure 1A; Efron, 1979). For each model–scenario combination, we sampled *N_ms_* trajectories with replacement from the submitted set in each of 20,000 bootstrap samples. In each bootstrap sample, we computed empirical quantiles at all 43 horizons on a grid of 99 interior centiles, the 0.025 and 0.975 quantiles, and the minimum and maximum. We calculated the quantile standard error of each estimated quantile as the standard deviation of its estimates across bootstrap samples.

We then examined how quantile sampling uncertainty depended on the local structure of the predictive distribution. Under independent sampling and standard regularity conditions, classical quantile sampling theory gives the approximate standard error of an empirical quantile as (Serfling, 1980, Sec. 2.3.3)

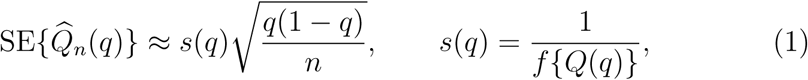

where *Q*(*q*) is the population quantile function, *f{Q*(*q*)*}* is its density at that quantile, and *s*(*q*) is quantile sparsity (Tukey, 1965). The factor 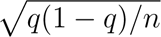 describes sampling uncertainty on the probability scale, while sparsity converts that uncertainty to the outcome scale. Quantiles in regions of lower predictive density thus have greater sampling uncertainty for a given trajectory count, while zero-density gaps can produce nonvanishing quantile standard errors even as the trajectory count increases. We used linear regression to evaluate how well this relationship explained observed quantile standard errors across 23 quantile levels (*q* = 0.01, 0.025, 0.05, 0.10, …, 0.95, 0.975, and 0.99), 43 horizons, and all model–scenario combinations. The Supplementary Material provides additional details on uncertainty estimation, sparsity estimation, nonvanishing quantile standard errors, and regression model comparisons.

### 2.3. Adaptive sample size determination based on statistical precision

Adaptive sample size determination monitors the sampling uncertainty of downstream statistics as simulated trajectories accumulate (Figure 1B; Hoad et al., 2010). Let *T* denote a statistic estimated from *n* trajectories and *Û_n_*(*T*) its estimated sampling uncertainty. Simulation can stop when

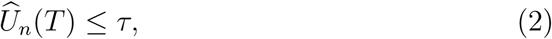

where *τ* is an uncertainty tolerance threshold. The statistic, uncertainty estimator, and tolerance depend on the intended downstream analysis. When multiple statistics require a common precision criterion, the rule can monitor their maximum estimated uncertainty. We applied this approach to predictive quantiles, using quantile standard error as the precision measure.

We evaluated adaptive sample size determination using 100 stopping experiments for each model–scenario combination. Each experiment sampled trajectories independently and with replacement from the corresponding model–scenario submission set. We limited each stopping experiment to the corresponding complete-submission trajectory count *N_ms_*.

We evaluated adaptive stopping at a set of trajectory-count checkpoints *C*, beginning at 50 and increasing in increments of 50, including the final available trajectory count when necessary. At each checkpoint, we estimated quantile standard errors using 20,000 bootstrap samples. For a monitored set of forecast horizons *H* = *{*1, …, 43*}* and quantile levels *S*, we determined the stopping count as

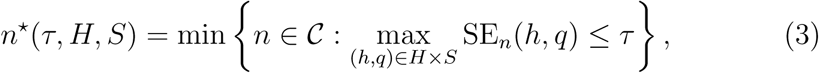

where SE*_n_*(*h, q*) is the standard error of the estimated quantile at probability level *q* and forecast horizon *h*, calculated from the first *n* sampled trajectories in each stopping experiment. If no checkpoint satisfied the criterion, we assigned *N_ms_* as the stopping count and recorded zero savings. We evaluated trajectory savings across different precision tolerances and monitored quantile sets. The Supplementary Material provides the complete tolerance sweep, quantile-set comparisons, and additional stopping summaries.

#### Downstream Ensemble Evaluation

We assessed whether reducing individual–model trajectory counts changed the resulting multi-model SMH ensembles using a high-savings stopping rule with *τ* = 7,500 (2.194 per 100,000) weekly incident hospitalizations and monitored quantiles *q* = 0.01, 0.025, 0.05, 0.10, …, 0.95 across all 43 forecast horizons. For each stopping experiment under this rule, we reconstructed three ensembles from the stopped model submissions and compared them with ensembles constructed from the corresponding complete submissions. We evaluated an equal-weight quantile median ensemble, an equal-weight linear opinion pool (LOP), and a trimmed LOP. These ensemble methods are described in related SMH work (Howerton et al., 2023; Shandross et al., 2026). We measured absolute differences between stopped and full ensemble quantiles across all 43 horizons, 23 quantile levels (*q* = 0.01, 0.025, 0.05, 0.10, …, 0.95, 0.975, and 0.99), and 100 stopping experiments per scenario.

### 2.4. A priori sample size determination based on CDF error

A priori sample size determination specifies the number of trajectories required to achieve a chosen level of precision before simulation begins (Figure 1C). We considered the maximum absolute difference between an empirical CDF and its underlying population CDF. The Dvoretzky–Kiefer–Wolfowitz (DKW) inequality bounds this error with a specified probability for independent and identically distributed (i.i.d.) observations (Dvoretzky et al., 1956; Massart, 1990).

For a maximum CDF error tolerance *ɛ*, confidence level 1*−α*, and number of CDFs *J*, a sufficient sample size is

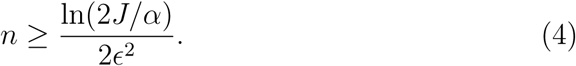

This sample size ensures that the maximum CDF error does not exceed *ɛ* across all *J* distributions with probability at least 1 *−α*. We illustrated these requirements for *J* = 1, *J* = 43, and *J* = 129 CDFs at a 95% confidence level. The Supplementary Material provides the derivation from the DKW inequality and its extension to simultaneous coverage.

We evaluated CDF estimation error in a simulation study using a trajectory simulator that generated 43-week hospitalization trajectories. We generated 35 independent samples of 10,000 trajectories and calculated maximum CDF errors relative to reference distributions estimated from 150,000 trajectories. We evaluated peak magnitude, peak timing, cumulative hospitalization burden, and incident hospitalization distributions at each of the 43 forecast horizons across sample sizes ranging from 50 to 10,000 trajectories. We summarized errors by their median and range across samples and compared them with the corresponding DKW bounds. The Supplementary Material further describes the trajectory simulator and CDF error calculations.

### 2.5. Analysis software

We used R and Python for our analyses. Ensemble reconstruction and visualization used the `hubUtils`, `hubEnsembles`, `CombineDistributions`, and `hubVis` R packages (Consortium of Infectious Disease Modeling Hubs et al., 2026; Shandross et al., 2026; Howerton et al., 2023).

## 3. Results

### 3.1. Quantile uncertainty varies across SMH models

Quantile standard errors varied substantially across models, scenarios, horizons, and quantiles, as illustrated for Scenario A in Figure 2 (see Supplementary Material for Scenarios B and C). Across the 33 model–scenario combinations, median standard errors across the 43 horizons varied widely: for *q* = 0.50, 6.5–599.3 (0.0019–0.1753 per 100,000); for *q* = 0.90, 30.3–968.8 (0.0089–0.2835 per 100,000); for *q* = 0.95, 32.8–1143.4 (0.0096–0.3345 per 100,000); and for *q* = 0.975, 40.0–1370.9 (0.0117–0.4011 per 100,000) weekly incident hospitalizations. These findings show that neither a common trajectory count nor a common quantile level guarantees the same numerical precision across submissions.

**Figure 2:**
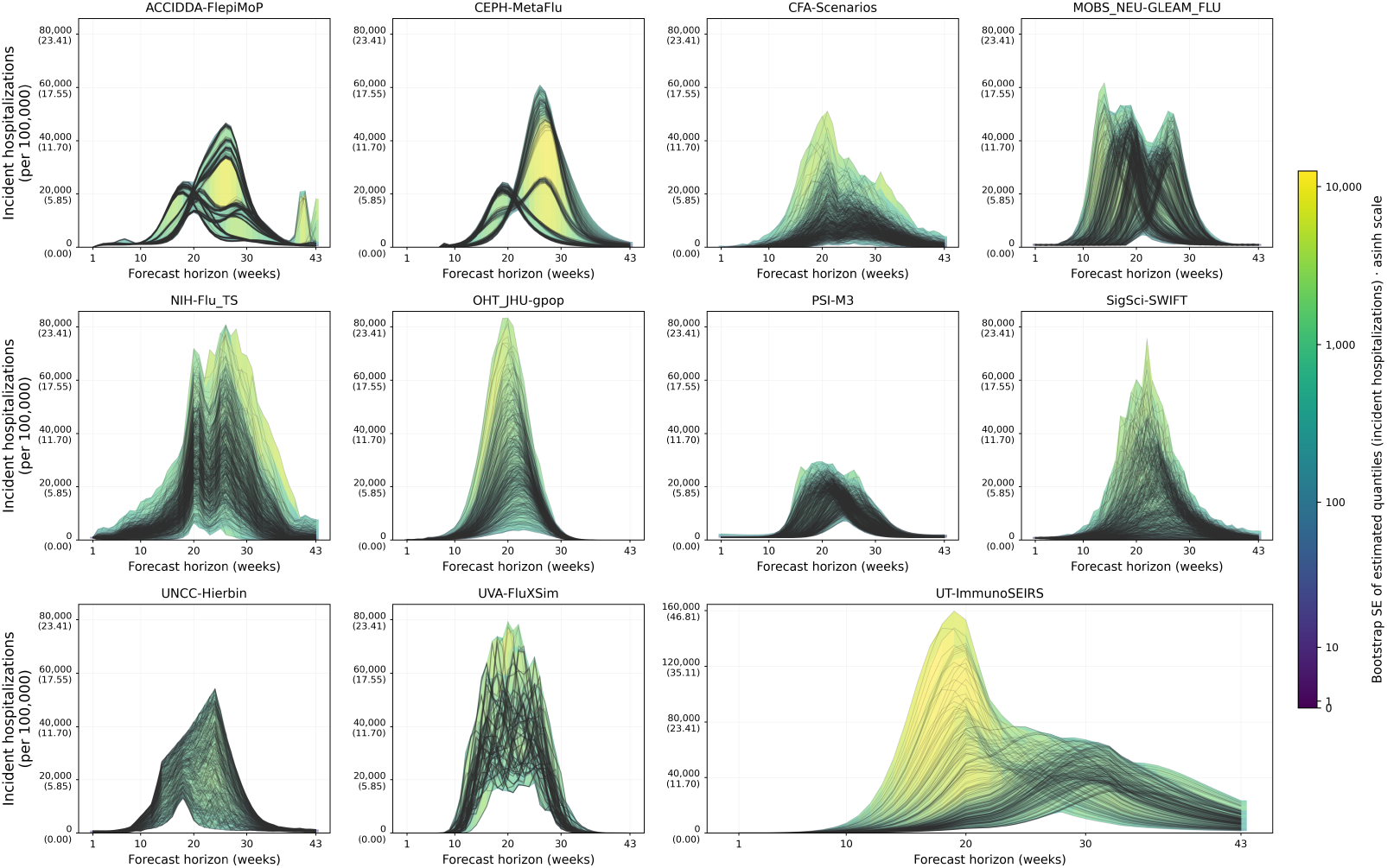
Submitted trajectories and quantile standard errors for Scenario A (business-as-usual). Each panel shows an individual model submission, with all trajectories overlaid in gray on quantile fans spanning the observed sample minimum (*q* = 0) through maximum (*q* = 1), with 99 interior centiles. Forecast horizon (weeks) is shown on the horizontal axis and weekly U.S. national incident hospitalizations on the vertical axis. Within each fan, color represents the quantile standard error of the corresponding estimated quantile, displayed using a shared inverse hyperbolic sine (asinh) color scale across models. All panels except UT-ImmunoSEIRS share a common hospitalization axis; UT-ImmunoSEIRS uses a separate scale to accommodate its larger predictions. Vertical-axis tick labels report hospitalization counts with corresponding rates per 100,000 population in parentheses.

### 3.2. Sparsity, quantile level, and sample size explain variation in quantile uncertainty

The observed heterogeneity in quantile standard errors is consistent with classical quantile sampling theory. The theory-derived predictor *ŝ*(*q*) 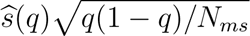 accounted for 91% of the observed variation in quantile standard error (*R*^2^ = 0.9099). The fitted relationship had intercept 9.92 incident hospitalizations (0.0029 per 100,000) and slope 0.9534. Absolute predictive magnitude added only Δ*R*^2^ = 0.00021. Sensitivity to the sparsity estimate and model comparisons are reported in the Supplementary Material.

Representative models illustrate how trajectory structure gives rise to this relationship (Figure 3). A high-savings submission exhibited relatively low quantile sparsity and low quantile standard errors throughout the projection horizons. In contrast, a low-savings submission exhibited pronounced increases in quantile sparsity at specific horizons, accompanied by corresponding increases in quantile standard errors.

**Figure 3:**
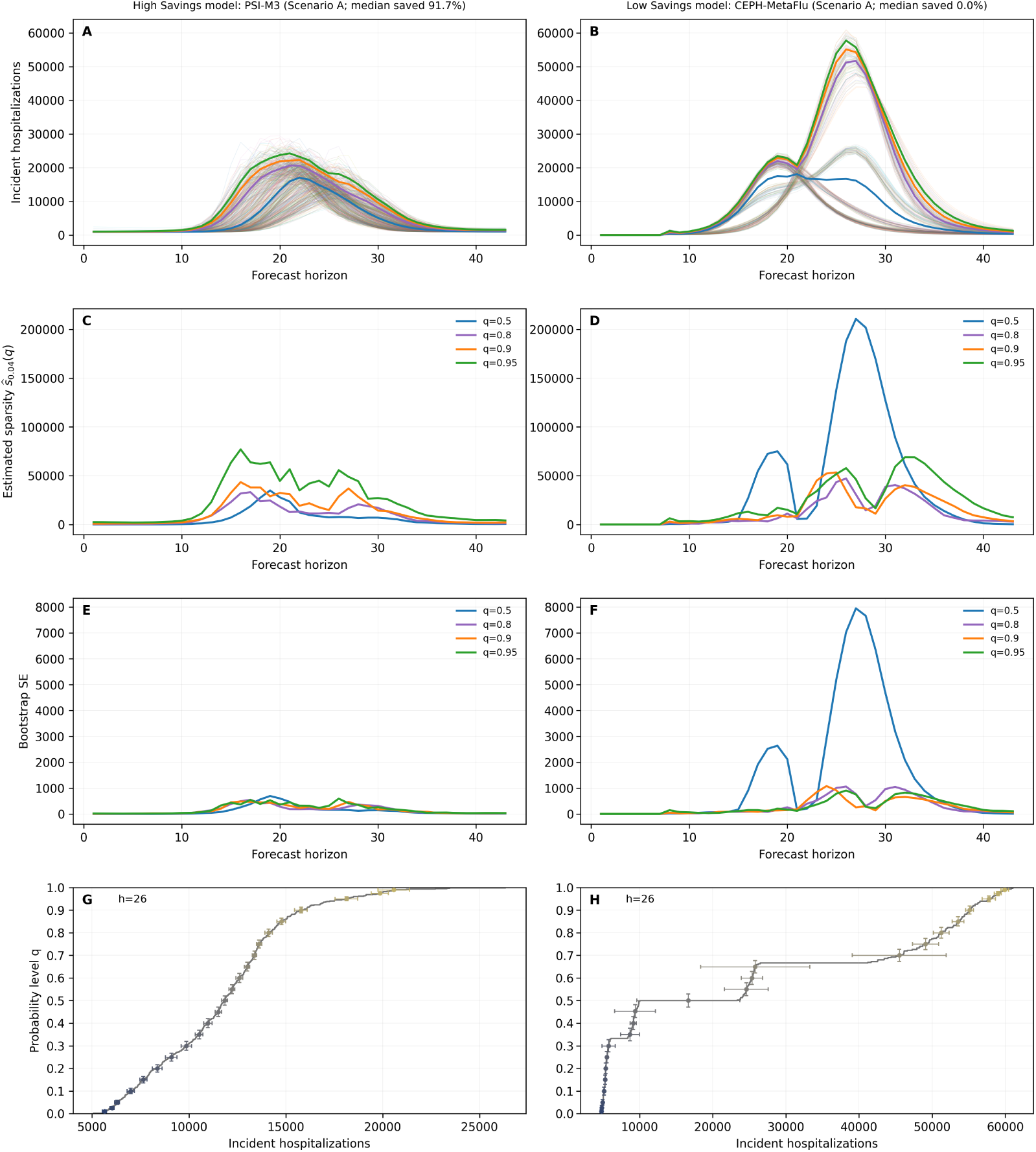
Representative high- and low-savings models illustrating the relationship between trajectory structure, quantile sparsity, and pointwise quantile and CDF standard error. (A–B) Submitted trajectories and pointwise quantiles at *q* = 0.50, 0.80, 0.90, and 0.95. (C–D) Finite-difference quantile sparsity estimates. (E–F) Standard errors of the corresponding quantiles. (G–H) Empirical CDFs at forecast horizon week 26, with horizontal and vertical error bars representing standard errors of pointwise quantile and CDF estimates, respectively.

### 3.3. Adaptive sample size determination adjusts trajectory count to uncertainty tolerance

Our stopping experiments showed that trajectory savings depended jointly on the quantile standard error tolerance and the monitored quantile set (see Supplementary Material). More permissive tolerances allowed earlier stopping, whereas extending the precision requirement farther into the predictive tails increased trajectory requirements.

The representative high-savings stopping rule (*τ* = 7,500 weekly incident hospitalizations; 2.194 per 100,000) yielded median trajectory savings of 72.2% and a median stopping count of 100 trajectories across 100 stopping experiments for each of 33 model–scenario pairs. The precision criterion was satisfied within the available trajectory budget in 74.2% of experiments, and the interquartile range of trajectory savings was 0%–83.3%.

Figure 4 shows marked differences in savings among individual models under this operating rule. Some models consistently satisfied the precision criterion after relatively few trajectories, others satisfied it only after using most of their available trajectories, and others did not satisfy it within the available trajectory count. Further investigation of low-savings models (ACCIDDA-FlepiMoP, CEPH-MetaFlu, and UT-ImmunoSEIRS) showed that monitored quantiles coinciding with CDF plateaus between adjacent support values *a* and *b* exhibited standard errors converging to the nonzero limit (*b − a*)*/*2 (see Supplementary Material).

**Figure 4:**
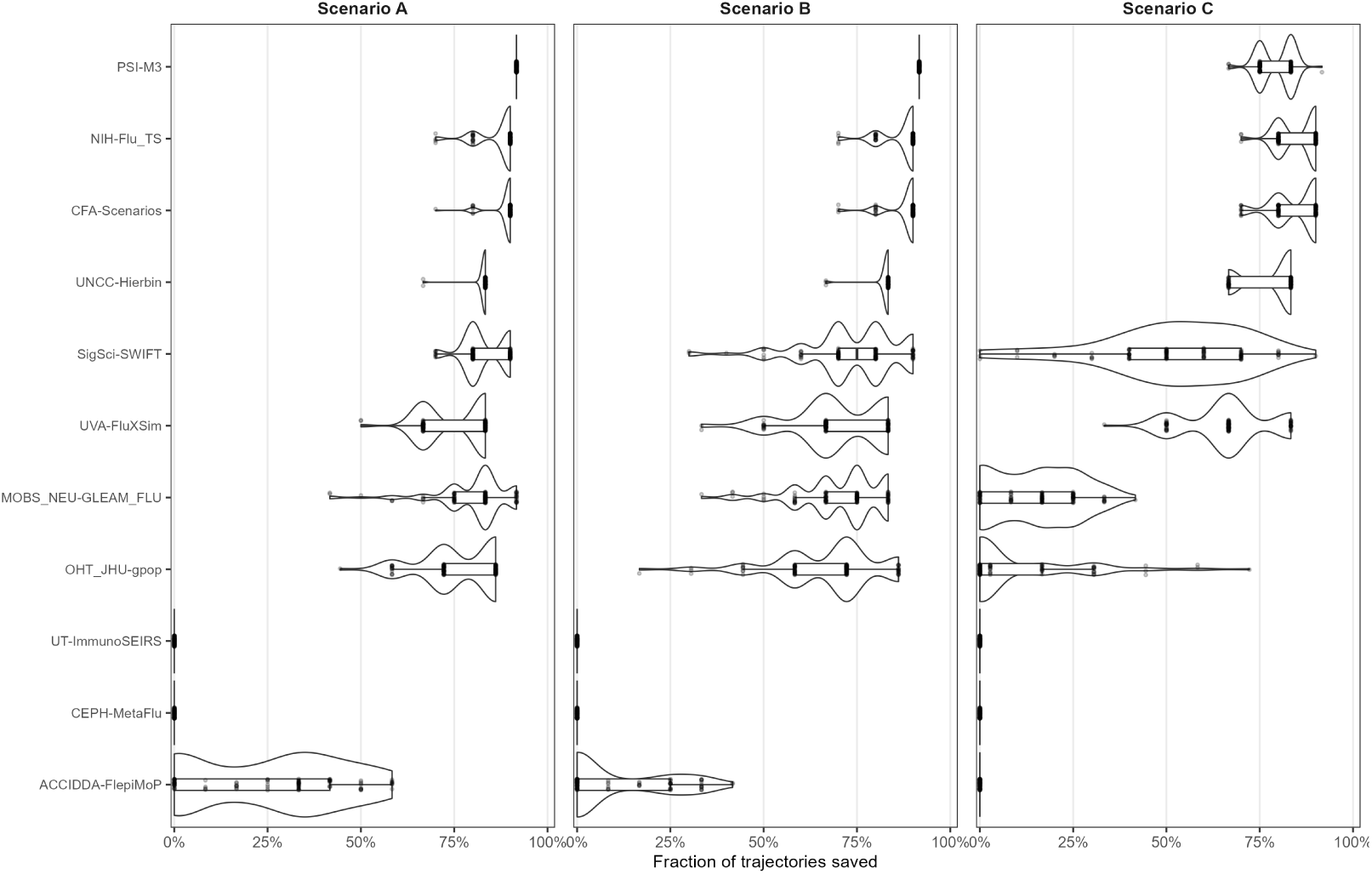
Trajectory savings across stopping experiments under the representative high-savings stopping rule. For each model and scenario, violin plots show the distribution of trajectory fraction saved across 100 stopping experiments; boxplots summarize the median and interquartile range, and points show experiment-level values. The stopping rule required quantile standard error no greater than 7,500 hospitalizations across all forecast horizons and monitored quantiles through *q* = 0.95. Experiments that did not satisfy the criterion before the complete submitted trajectory count contribute zero savings.

Scenario-level differences were also pronounced. Median trajectory savings were 83.3% under scenario A (business-as-usual vaccine coverage), 75.0% under scenario B (35% lower coverage among people younger than 65 years), and 50.0% under scenario C (no vaccination).

### 3.4. Reduced trajectory counts produce limited changes in downstream ensemble projections

We reconstructed the three ensemble distributions using submissions stopped under the high-savings stopping rule and compared them with the corresponding full-trajectory ensembles. Across scenarios, median absolute stopped–versus–full deviations ranged from 58.1 to 60.9 (0.0170–0.0178 per 100,000) incident hospitalizations for the untrimmed LOP, 50.9 to 53.0 (0.0149–0.0155 per 100,000) for the trimmed LOP, and 82.0 to 87.7 (0.0240–0.0257 per 100,000) for the quantile-median ensemble. Corresponding 95th-percentile absolute deviations were 1,131.3–1,363.8 (0.331–0.399 per 100,000) incident hospitalizations for the untrimmed LOP, 1,146.1–1,415.2 (0.335–0.414 per 100,000) for the trimmed LOP, and 1,981.3–2,699.7 (0.580–0.790 per 100,000) for the quantile-median ensemble.

Figure 5 illustrates the stopped and full predictive distributions for one selected Scenario A stopping experiment. Across the quantile-median, untrimmed LOP, and trimmed LOP ensembles, the stopped and full distributions closely overlapped over most of the 43-week projection horizon, including their 50%, 80%, 90%, and 95% central prediction interval bounds.

**Figure 5:**
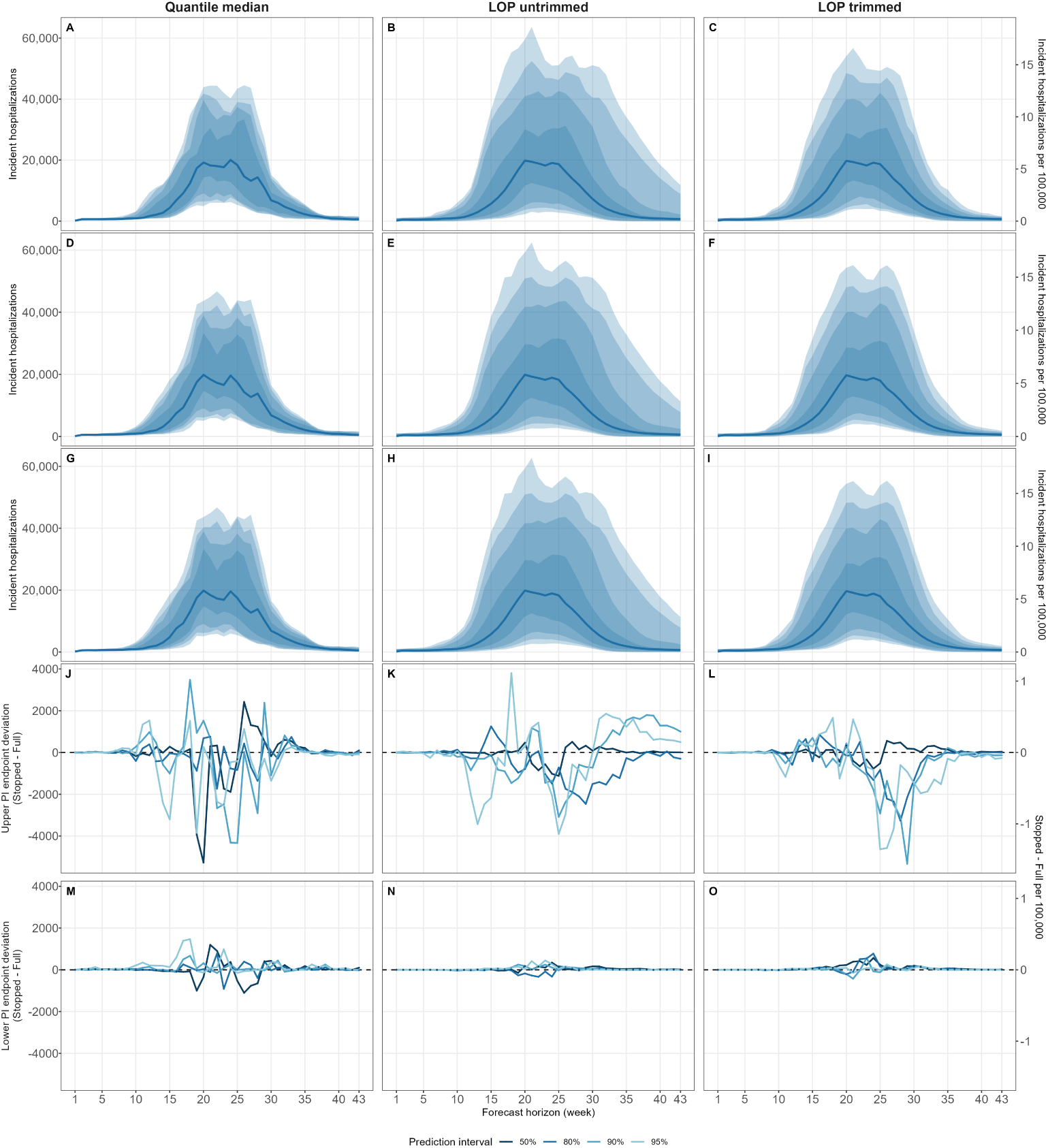
Ensemble comparison for one selected Scenario A stopping experiment using the representative stopping rule (*τ* = 7,500 hospitalizations; 2.194 per 100,000). Columns show the equal-weight quantile median, untrimmed linear opinion pool (LOP), and exterior-CDF-trimmed LOP (*n*_trim_ = 2). The first three rows show the stopped, full, and official SMH ensembles, respectively, with medians and 50%, 80%, 90%, and 95% prediction intervals. The official ensembles use team-submitted quantiles when available (from MOBS_NEU-GLEAM_FLU and NIH-Flu_TS in this round). Our reconstructions derive quantiles from submitted trajectories. The bottom two rows show stopped-minus-full deviations in upper and lower interval endpoints, isolating the effects of early stopping. The right-hand vertical axes express hospitalizations per 100,000 population.

### 3.5. A priori sample size determination bounds CDF estimation error for public health outcomes

The DKW inequality gives a maximum CDF-error bound that decreases proportionally to *n^−^*^1^*^/^*^2^ at a fixed confidence level 1 *− α*. Simultaneous coverage across additional distributions increases the multiplicative constant without changing this convergence rate (Figure 6B). At a confidence level of 0.95, a maximum CDF-error bound of 0.05 requires 738 trajectories for a single CDF, 2.02 times as many for 43 CDFs, and 2.32 times as many for 129 CDFs.

**Figure 6:**
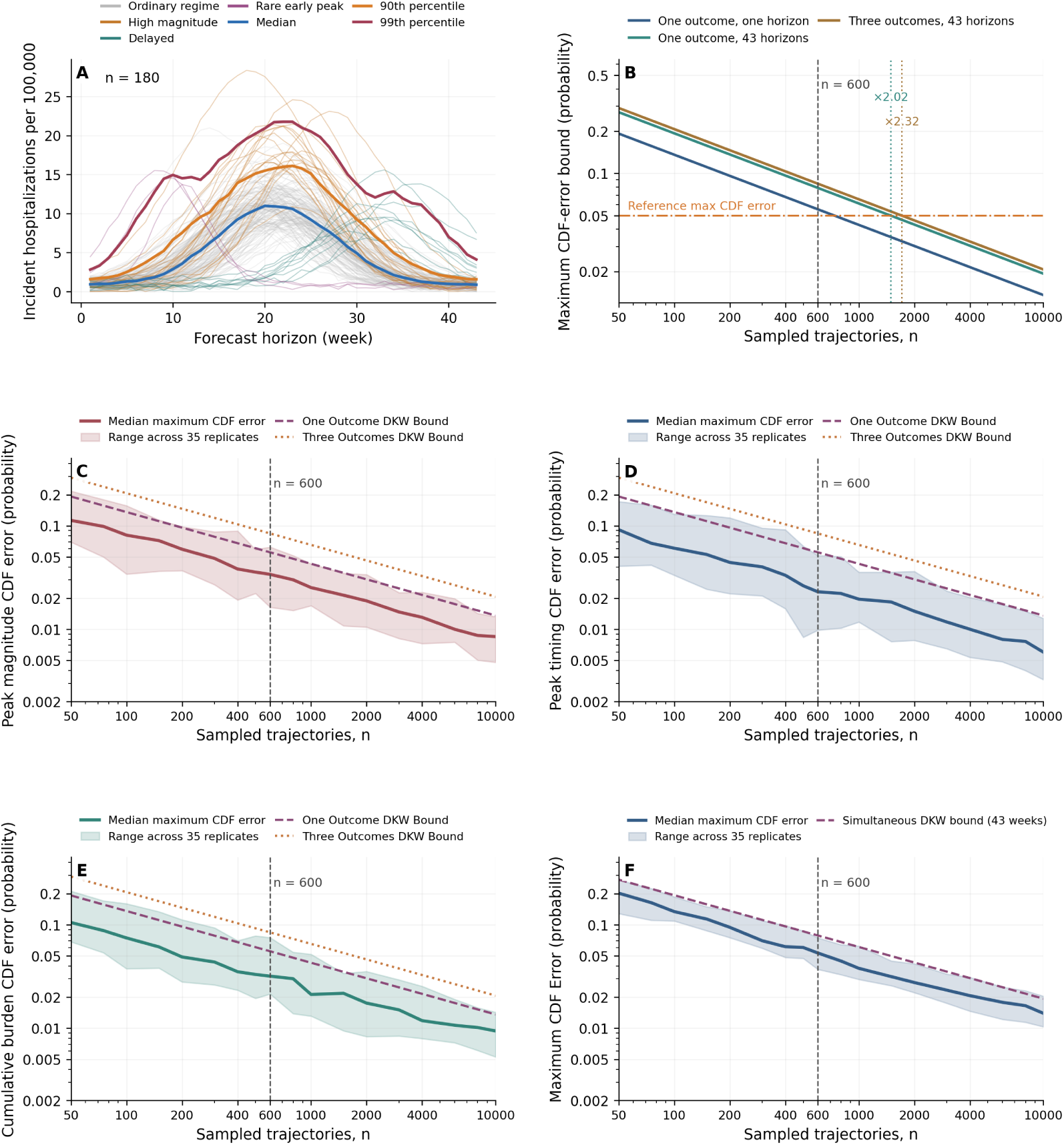
CDF estimation precision in epidemic simulations. (A) Simulated epidemic trajectories and pointwise predictive quantiles. (B) Dvoretzky–Kiefer–Wolfowitz (DKW) bounds at 95% confidence for different simultaneous coverage requirements. The line at *n* = 600 marks the maximum SMH submission size; the other vertical lines indicate sample sizes relative to the single-CDF requirement of 738 trajectories for a maximum CDF error bound of 0.05. (C–E) Median and range of maximum CDF errors across 35 simulation replicates for peak magnitude, peak timing, and cumulative burden, compared with one- and three-outcome DKW bounds. (F) Median and range of maximum CDF error across 35 simulation replicates for 43 weekly hospitalization distributions, compared with the simultaneous 43-CDF DKW bound.

In our simulation study, observed maximum CDF discrepancies relative to the 150,000-trajectory reference distributions decreased with increasing sample size for peak magnitude, peak timing, and cumulative hospitalization burden (Figure 6C–E). At 600 trajectories, median errors across 35 independent replicates were 0.0339, 0.0230, and 0.0319, respectively. At 10,000 trajectories, these decreased to 0.0085, 0.0060, and 0.0094. The empirical errors were generally smaller than the corresponding DKW bounds, consistent with their role as distribution–free upper bounds.

Maximum CDF error across the 43 weekly marginal hospitalization distributions similarly decreased with increasing sample size (Figure 6F). The median decreased from 0.0533 (range: 0.0371–0.0748) at 600 trajectories to 0.0139 (range: 0.0103–0.0204) at 10,000 trajectories. These results illustrate convergence in both selected trajectory-derived outcomes and the weekly marginal predictive distributions.

## 4. Discussion

Quantile estimation precision varied substantially across influenza models, scenarios, forecast horizons, and quantile levels, demonstrating that a common trajectory count does not imply a common level of numerical precision. This heterogeneity was consistent with classical quantile sampling theory: local quantile sparsity translates probability-level sampling variability into outcome-scale uncertainty (Serfling, 1980; Tukey, 1965). Under standard regularity conditions, quantile sparsity and sample size therefore provide a basis for predicting quantile standard errors and anticipating the simulation effort needed to achieve a specified precision. At empirical CDF plateaus, however, quantile standard errors converged to nonzero limits, demonstrating that additional trajectories do not necessarily improve quantile precision indefinitely, even as CDF estimation becomes more precise. This is consistent with theoretical results on sample quantile oscillation at nonunique population quantiles (Ramachandramurty and Rao, 1973).

Adaptive sample size determination accommodated this heterogeneity by allowing different models to stop at different trajectory counts under the same quantile precision requirements. Lower uncertainty tolerances and monitoring more extreme quantiles (e.g., 0.99) increased trajectory requirements, sometimes preventing the precision criterion from being satisfied within the available submission sizes of 300–600 trajectories. Nevertheless, the representative high–savings stopping rule achieved median trajectory savings of 72.2% while generally preserving close agreement between stopped and full–submission ensembles. Trajectory savings also decreased across scenarios with lower vaccination coverage, indicating that reduced vaccination was associated with greater quantile uncertainty and increased simulation requirements. The SMH’s matched parameter scenario design strengthens this interpretation by controlling parameter variation across vaccination scenarios.

Our simulation study demonstrated a complementary approach to sample size determination based on CDF estimation precision. Distribution–free CDF bounds (Dvoretzky et al., 1956; Massart, 1990) provide a priori sample size requirements for specified error tolerances and confidence levels, including simultaneous coverage across multiple outcomes and forecast horizons. CDF error bounds decrease at a rate proportional to *n^−^*^1^*^/^*^2^ for fixed *J* and *α*, while the required sample size grows logarithmically with the number of distributions *J* and the inverse failure probability 1*/α* for a fixed error tolerance *ɛ*. Empirical CDF errors decreased with increasing trajectory count, consistent with these theoretical bounds. These guarantees remain applicable to i.i.d. samples even when quantile standard errors do not vanish, since CDF estimation error can continue decreasing despite persistent quantile uncertainty. A priori sample size determination therefore provides an alternative when precise estimation of particular quantiles is difficult, when CDF estimation is itself the objective, when trajectories are intended for broader downstream reuse, or when generating additional trajectories is computationally inexpensive.

Overall, these findings demonstrate how modelers can determine simulation sample sizes either adaptively or a priori, tailoring computational effort to the precision required for downstream applications and reuse of simulation outputs.

### 4.1. Recommendations for epidemiological simulation practice

Before simulation, individual modelers should specify their downstream quantities of interest, precision measures, and uncertainty tolerances. For adaptive sample size determination, these specifications include the monitored statistics and forecast horizons, uncertainty tolerances in the statistics’ native units (e.g., incident hospitalizations), initial trajectory count, evaluation checkpoints, and maximum trajectory budget. For a priori sample size determination, modelers should specify the CDF error tolerance *ɛ*, confidence level 1 *− α*, and number of distributions *J* requiring simultaneous coverage.

When coordinating multiple models, SMHs can establish common precision objectives and reporting requirements while allowing participating teams to select their own trajectory–generation procedures, precision estimators, and evaluation checkpoints. Hubs should request documentation of these procedures, the resulting trajectory counts, and achieved precision to support interpretation and comparison across models.

We recommend adaptive sample size determination when the analysis targets specific statistics and a priori sample size determination when it requires precise distribution estimation. Modelers can also combine these approaches, stopping simulation when either precision criterion is satisfied. When combined with adaptive stopping, the a priori DKW sample size bound serves as a principled maximum trajectory count, even when quantile standard errors remain large because of sparse regions or CDF plateaus. Modelers should report the resulting trajectory count and which criterion was satisfied, since meeting either precision requirement does not necessarily imply that the other was met.

Modelers and SMHs anticipating broader reuse of simulation outputs should consider precision requirements beyond their immediate analyses (Sherratt et al., 2024). A trajectory count sufficient for selected statistics may provide inadequate precision for other statistics examined in subsequent analyses. We therefore recommend prioritizing a priori CDF precision across multiple outcomes and forecast horizons using Eq. 4 when broad reuse is anticipated or generating additional trajectories is computationally inexpensive, even if adaptive stopping would permit earlier termination.

### 4.2. Sampling assumptions and applicability across models

Adaptive sample size determination requires representative cumulative trajectory samples at successive evaluation checkpoints and precision estimators appropriate to the trajectory–generation procedure. The nonparametric bootstrap used here assumes i.i.d. trajectories. The DKW inequality similarly assumes i.i.d. observations for each CDF, with each trajectory contributing one observation per outcome and forecast horizon, while allowing dependence across outcomes and horizons within a trajectory.

To satisfy the i.i.d. assumption, modelers can generate trajectories through independent stochastic realizations of a model, independent draws of uncertain model inputs, or both. Models using calibrated parameter sets, parameter grids, or systematic sweeps can generate i.i.d. trajectories by assigning probabilities to these inputs and sampling independently. Models involving spatial aggregation (e.g., combining state-level projections into national projections) or multiple submodels can also generate i.i.d. trajectories by independently repeating the complete simulation and aggregation procedure.

For other trajectory–generation procedures, modelers must account for their sampling properties when estimating precision. Established approaches include variance estimation for stratified sampling and other variance-reduction techniques (Chu and Nakayama, 2012), Latin hypercube sampling (Dong and Nakayama, 2017), importance sampling (Liu and Yang, 2012), Markov chain Monte Carlo (Doss et al., 2014), and randomized quasi-Monte Carlo (Kaplan et al., 2019). These approaches may support adaptive sample size determination when successive trajectory samples remain representative and precision is evaluated using estimators and checkpoints appropriate to the sampling design.

### 4.3. Limitations and future directions

For our empirical stopping experiment, we sampled with replacement from trajectory sets submitted to the SMH rather than generating new trajectories from the underlying models. Consequently, our uncertainty estimates characterize sampling from the empirical submitted distributions, while our stopped ensemble comparisons measure deviations relative to full-submission references.

Beyond these limitations of retrospective evaluation, our first crossing quantile standard error stopping rule may stop prematurely when estimated uncertainty temporarily falls below the specified tolerance. Future stopping rules could instead use confidence sequence widths to provide time-uniform coverage guarantees under sequential monitoring (Howard and Ramdas, 2022).

Finally, our empirical analysis covers one influenza SMH round and national hospitalization projections. Evaluations across other pathogens, geographic scales, demographic groups, and outcomes would help establish the broader applicability of these approaches. Future work should investigate how model–specific quantile and CDF uncertainty propagates through ensemble construction and how ensemble methods can account for this uncertainty.

## 5. Code and Data Availability

The influenza SMH trajectory submissions and associated model metadata analyzed in this study are publicly available in the MIDAS Network’s Flu SMH repository at a historical commit (January 26, 2026): GitHub repository. Code for the quantile uncertainty analyses, quantile-sampling comparisons, adaptive stopping evaluation, ensemble reconstruction, and simulation study are available on GitHub.

## Data Availability

The influenza scenario modeling hub trajectory submissions and associated model metadata analyzed in this study are publicly available in the MIDAS Network's Flu Scenario Modeling Hub repository at a historical commit (January 26, 2026): https://github.com/midas-network/flu-scenario-modeling-hub/tree/dc81b85485dd4e268a8be4ef7a87d78cee294a01. Code for the quantile uncertainty analyses, quantile-sampling comparisons, adaptive stopping evaluation, ensemble reconstruction, and simulation study is available at https://github.com/bpanny/epi-sim-precision.

https://github.com/bpanny/epi-sim-precision

## CRediT authorship contribution statement

**Benjamin Panny:** Conceptualization, Data curation, Formal analysis, Investigation, Methodology, Software, Validation, Visualization, Writing – original draft, Writing – review & editing. **M. Amin Rahimian:** Conceptualization, Formal analysis, Investigation, Methodology, Project administration, Resources, Supervision, Writing – review & editing. **Praveen Kumar:** Conceptualization, Formal analysis, Investigation, Methodology, Software, Supervision, Writing – review & editing. **Harry Hochheiser:** Conceptualization, Funding acquisition, Investigation, Methodology, Project administration, Resources, Supervision, Writing – review & editing.

## Acknowledgments

We thank Srini Venkatramanan for helpful discussions and Lucie Contamin for guidance on reproducing the SMH ensemble construction procedures.

## Declaration of generative AI and AI-assisted technologies in the manuscript preparation process

The authors used ChatGPT to assist with drafting and revising the manuscript through an iterative, author-directed process. The authors reviewed and edited the resulting content as needed, and take full responsibility for the content of the manuscript.

## References

Borchering, R.K., Healy, J.M., Cadwell, B.L., Johansson, M.A., Slayton, R.B., Wallace, M., Biggerstaff, M., 2023. Public health impact of the U.S. Scenario Modeling Hub. Epidemics 44, 100705. URL: https://www.sciencedirect.com/science/article/pii/S1755436523000415, doi:10.1016/j.epidem.2023.100705.

Briggs, A.H., Weinstein, M.C., Fenwick, E.A.L., Karnon, J., Sculpher, M.J., Paltiel, A.D., 2012. Model Parameter Estimation and Uncertainty Analysis: A Report of the ISPOR-SMDM Modeling Good Research Practices Task Force Working Group–6. Medical Decision Making 32, 722–732. URL: 10.1177/0272989X12458348, doi:10.1177/0272989X12458348.

Chen, E.J., Kelton, W.D., 2006. Quantile and tolerance-interval estimation in simulation. European Journal of Operational Research 168, 520–540. URL: https://www.sciencedirect.com/science/article/pii/S0377221704003248, doi:10.1016/j.ejor.2004.04.040.

Chu, F., Nakayama, M.K., 2012. Confidence intervals for quantiles when applying variance-reduction techniques. ACM Transactions on Modeling and Computer Simulation (TOMACS) 22, 10:1–10:25. URL: https://dl.acm.org/doi/10.1145/2133390.2133394, doi:10.1145/2133390.2133394.

Consortium of Infectious Disease Modeling Hubs, Kerr, M., Borchering, R., Castro Rivadeneira, A.J., Contamin, L., Funk, S., Hochheiser, H., Howerton, E., Krystalli, A., Shandross, L., Reich, N.G., 2026. A software platform for collaborative infectious disease modelling. Nature Health URL: https://www.nature.com/articles/s44360-026-00145-7, doi:10.1038/s44360-026-00145-7.

Cramer, E.Y., Huang, Y., Wang, Y., Ray, E.L., Cornell, M., Bracher, J., Brennen, A., Rivadeneira, A.J.C., Gerding, A., House, K., Jayawardena, D., Kanji, A.H., Khandelwal, A., Le, K., Mody, V., Mody, V., Niemi, J., Stark, A., Shah, A., Wattanchit, N., Zorn, M.W., Reich, N.G., 2022. The United States COVID-19 Forecast Hub dataset. Scientific Data 9, 462. URL: https://www.nature.com/articles/s41597-022-01517-w, doi:10.1038/s41597-022-01517-w.

Dong, H., Nakayama, M.K., 2017. Quantile Estimation with Latin Hyper-cube Sampling. Operations Research 65, 1678–1695. URL: https://pubsonline.informs.org/doi/10.1287/opre.2017.1637, doi:10.1287/opre.2017.1637.

Doss, C.R., Flegal, J.M., Jones, G.L., Neath, R.C., 2014. Markov chain Monte Carlo estimation of quantiles. Electronic Journal of Statistics 8, 2448–2478. URL: https://projecteuclid.org/journals/electronic-journal-of-statistics/volume-8/issue-2/Markov-chain-Monte-Carlo-estimation-of-quantiles/10.1214/14-EJS957.full, doi:10.1214/14-EJS957.

Dvoretzky, A., Kiefer, J., Wolfowitz, J., 1956. Asymptotic Minimax Character of the Sample Distribution Function and of the Classical Multinomial Estimator. The Annals of Mathematical Statistics 27, 642–669. URL: https://projecteuclid.org/journals/annals-of-mathematical-statistics/volume-27/issue-3/Asymptotic-Minimax-Character-of-the-Sample-Distribution-Function-and-of/10.1214/aoms/1177728174.full, doi:10.1214/aoms/1177728174.

D’Agostino McGowan, L., Grantz, K.H., Murray, E., 2021. Quantifying Uncertainty in Mechanistic Models of Infectious Disease. American Journal of Epidemiology 190, 1377–1385. URL: 10.1093/aje/kwab013, doi:10.1093/aje/kwab013.

Efron, B., 1979. Bootstrap Methods: Another Look at the Jackknife. The Annals of Statistics 7, 1–26. URL: https://projecteuclid.org/journals/annals-of-statistics/volume-7/issue-1/Bootstrap-Methods-Another-Look-at-the-Jackknife/10.1214/aos/1176344552.full, doi:10.1214/aos/1176344552.

Hoad, K., Robinson, S., Davies, R., 2010. Automated selection of the number of replications for a discrete-event simulation. JORS 61, 1632–1644. doi:10.1057/jors.2009.121.

Howard, S.R., Ramdas, A., 2022. Sequential estimation of quantiles with applications to A/B testing and best-arm identification. Bernoulli 28, 1704–1728. URL: https://projecteuclid.org/journals/bernoulli/volume-28/issue-3/Sequential-estimation-of-quantiles-with-applications-to-A-B-testing/10.3150/21-BEJ1388.full, doi:10.3150/21-BEJ1388.

Howerton, E., Runge, M.C., Bogich, T.L., Borchering, R.K., Inamine, H., Lessler, J., Mullany, L.C., Probert, W.J.M., Smith, C.P., Truelove, S., Viboud, C., Shea, K., 2023. Context-dependent representation of within- and between-model uncertainty: aggregating probabilistic predictions in infectious disease epidemiology. Journal of The Royal Society Interface 20, 20220659. URL: 10.1098/rsif.2022.0659, doi:10.1098/rsif.2022.0659.

Jackson, C.H., Baio, G., Heath, A., Strong, M., Welton, N.J., Wilson, E.C., 2022. Value of Information Analysis in Models to Inform Health Policy. Annual Review of Statistics and Its Application 9, 95–118. URL: https://www.annualreviews.org/content/journals/10.1146/annurev-statistics-040120-010730, doi:10.1146/annurev-statistics-040120-010730.

Kaplan, Z.T., Li, Y., Nakayama, M.K., Tuffin, B., 2019. Randomized Quasi-Monte Carlo for Quantile Estimation, in: 2019 Winter Simulation Conference (WSC), pp. 428–439. URL: https://ieeexplore.ieee.org/document/9004679, doi:10.1109/WSC40007.2019.9004679. iSSN: 1558-4305.

Liu, J., Yang, X., 2012. The Convergence Rate and Asymptotic Distribution of the Bootstrap Quantile Variance Estimator for Importance Sampling. Advances in Applied Probability 44, 815–841. URL: https://www.cambridge.org/core/journals/advances-in-applied-probability/article/convergence-rate-and-asymptotic-distribution-of-the-bootstrap-quantile-variance-estimator-for-importance-sampling/1B40501C7AC5409CDADC48374A466669, doi:10.1239/aap/1346955266.

Loo, S.L., Howerton, E., Contamin, L., Smith, C.P., Borchering, R.K., Mullany, L.C., Bents, S., Carcelen, E., Jung, S.m., Bogich, T., van Panhuis, W.G., Kerr, J., Espino, J., Yan, K., Hochheiser, H., Runge, M.C., Shea, K., Lessler, J., Viboud, C., Truelove, S., 2024. The US COVID-19 and Influenza Scenario Modeling Hubs: Delivering long-term projections to guide policy. Epidemics 46, 100738. URL: https://www.sciencedirect.com/science/article/pii/S1755436523000749, doi:10.1016/j.epidem.2023.100738.

Lu, X., Borgonovo, E., 2023. Global sensitivity analysis in epidemiological modeling. European Journal of Operational Research 304, 9–24. URL: https://pmc.ncbi.nlm.nih.gov/articles/PMC8592916/, doi:10.1016/j.ejor.2021.11.018.

Massart, P., 1990. The Tight Constant in the Dvoretzky-Kiefer-Wolfowitz Inequality. The Annals of Probability 18, 1269–1283. URL: https://projecteuclid.org/journals/annals-of-probability/volume-18/issue-3/The-Tight-Constant-in-the-Dvoretzky-Kiefer-Wolfowitz-Inequality/10.1214/aop/1176990746.full, doi:10.1214/aop/1176990746.

Mhade, S., Bhosekar, U., Hill, M.D., Sinclair, S., Agrawal, S., Guerrini, J., Pletz, K., Zou, L., Koebcke, A., Kummer, A.G., Ventura, P.C., Del Valle, S.Y., Chinazzi, M., Litvinova, M., Vespignani, A., Ajelli, M., 2026. Mapping the landscape of individual-based models for respiratory pathogen transmission in the pandemic and post-pandemic era (2020–2024): A systematic review. Epidemics 56, 100924. URL: https://www.sciencedirect.com/science/article/pii/S175543652600040X, doi:10.1016/j.epidem.2026.100924.

Morris, T.P., White, I.R., Crowther, M.J., 2019. Using simulation studies to evaluate statistical methods. Statistics in Medicine 38, 2074–2102. URL: https://onlinelibrary.wiley.com/doi/abs/10.1002/sim.8086, doi:10.1002/sim.8086.

Ramachandramurty, P.V., Rao, M.S., 1973. Some Comments on Quantiles and Order Statistics. Canadian Mathematical Bulletin 16, 289–293. URL: https://www.cambridge.org/core/journals/canadian-mathematical-bulletin/article/some-comments-on-quantiles-and-order-statistics/3A8338A379B82569CF4B59D5347EDFE9, doi:10.4153/CMB-1973-048-1.

Reich, N.G., Lessler, J., Funk, S., Viboud, C., Vespignani, A., Tibshirani, R.J., Shea, K., Schienle, M., Runge, M.C., Rosenfeld, R., Ray, E.L., Niehus, R., Johnson, H.C., Johansson, M.A., Hochheiser, H., Gardner, L., Bracher, J., Borchering, R.K., Biggerstaff, M., 2022. Collaborative Hubs: Making the Most of Predictive Epidemic Modeling. American Journal of Public Health 112, 839–842. URL: https://ajph.aphapublications.org/doi/10.2105/AJPH.2022.306831, doi:10.2105/AJPH.2022.306831.

Runge, M.C., Shea, K., Howerton, E., Yan, K., Hochheiser, H., Rosenstrom, E., Probert, W.J.M., Borchering, R., Marathe, M.V., Lewis, B., Venkatramanan, S., Truelove, S., Lessler, J., Viboud, C., 2024. Scenario design for infectious disease projections: Integrating concepts from decision analysis and experimental design. Epidemics 47, 100775. URL: https://www.sciencedirect.com/science/article/pii/S1755436524000367, doi:10.1016/j.epidem.2024.100775.

Scenario Modeling Hub, 2026. Flu Scenario Modeling Hub. URL: https://github.com/midas-network/flu-scenario-modeling-hub/tree/dc81b85485dd4e268a8be4ef7a87d78cee294a01.

Serfling, R.J., 1980. Approximation theorems of mathematical statistics. John Wiley & Sons.

Shandross, L., Howerton, E., Contamin, L., Hochheiser, H., Krystalli, A., Consortium of Infectious Disease Modeling Hubs, Reich, N.G., Ray, E.L., 2026. Multi-Model Ensembles in Infectious Disease and Public Health: Methods, Interpretation, and Implementation in R. Statistics in Medicine 45, e70333. doi:10.1002/sim.70333.

Shea, K., Tildesley, M.J., Runge, M.C., Fonnesbeck, C.J., Ferrari, M.J., 2014. Adaptive Management and the Value of Information: Learning Via Intervention in Epidemiology. PLOS Biology 12, e1001970. URL: https://journals.plos.org/plosbiology/article?id=10.1371/journal.pbio.1001970, doi:10.1371/journal.pbio.1001970.

Sherratt, K., Srivastava, A., Ainslie, K., Singh, D.E., Cublier, A., Marinescu, M.C., Carretero, J., Garcia, A.C., Franco, N., Willem, L., Abrams, S., Faes, C., Beutels, P., Hens, N., Müller, S., Charlton, B., Ewert, R., Paltra, S., Rakow, C., Rehmann, J., Conrad, T., Schütte, C., Nagel, K., Abbott, S., Grah, R., Niehus, R., Prasse, B., Sandmann, F., Funk, S., 2024. Characterising information gains and losses when collecting multiple epidemic model outputs. Epidemics 47, 100765. doi:10.1016/j.epidem.2024.100765.

Tukey, J.W., 1965. Which part of the sample contains the information? Proceedings of the National Academy of Sciences 53, 127–134. URL: https://pnas.org/doi/full/10.1073/pnas.53.1.127, doi:10.1073/pnas.53.1.127.

