## Supplementary Material for "Precision-Based Sample Size Determination for Epidemiological Simulations"

[*]Corresponding authors
*Email addresses:* `bmp83@pitt.edu` (Benjamin Panny), `rahimian@pitt.edu` (M. Amin Rahimian), `prk52@pitt.edu` (Praveen Kumar), `harryh@pitt.edu` (Harry Hochheiser)

**5 Complete joint stopping sweep** **9**
- Table 3: Complete joint stopping sweep . . . . . . . . . . . . . . . . 9
- Figure 4: Joint adaptive stopping: median trajectory savings . . . . 10

**6 Quantile sampling at empirical CDF plateaus** **10**
- Figure 5: Quantile standard error convergence at empirical CDF gaps 11

**7 Ensemble validation across vaccination scenarios** **11**
- Figure 6: Ensemble validation under Scenario B . . . . . . . . . . . 12
- Figure 7: Ensemble validation under Scenario C . . . . . . . . . . . 13

**8 A priori sample size calculation from the DKW inequality** **13**

**9 Trajectory simulator and CDF-error evaluation** **14**

### 1. Quantile uncertainty estimation and sparsity calculation

For each model–scenario pair, a nonparametric bootstrap drew $N_{ms}$ complete trajectories with replacement from the submitted trajectories in each of 20,000 replicates. Let $\widehat{Q}^{(b)}(h,q)$ be the estimated quantile at horizon $h$ and probability $q$ in bootstrap replicate $b$, and let $\overline{Q}(h,q)$ be the mean across replicates. We calculated the quantile standard error as

$$\widehat{\mathrm{SE}}_{\mathrm{boot}}(h,q) = \sqrt{\frac{1}{B-1}\sum_{b=1}^{B}\left[\widehat{Q}^{(b)}(h,q) - \overline{Q}(h,q)\right]^2}, \qquad B = 20{,}000. \tag{1}$$

We calculated empirical quantiles from the ordered observations, using linear interpolation when the quantile position fell between adjacent order statistics.

We converted hospitalization counts to rates per 100,000 population using the 2025 U.S. Census population estimate of 341,784,857 (U.S. Census Bureau, 2025).

### 2. Quantile uncertainty across vaccination scenarios

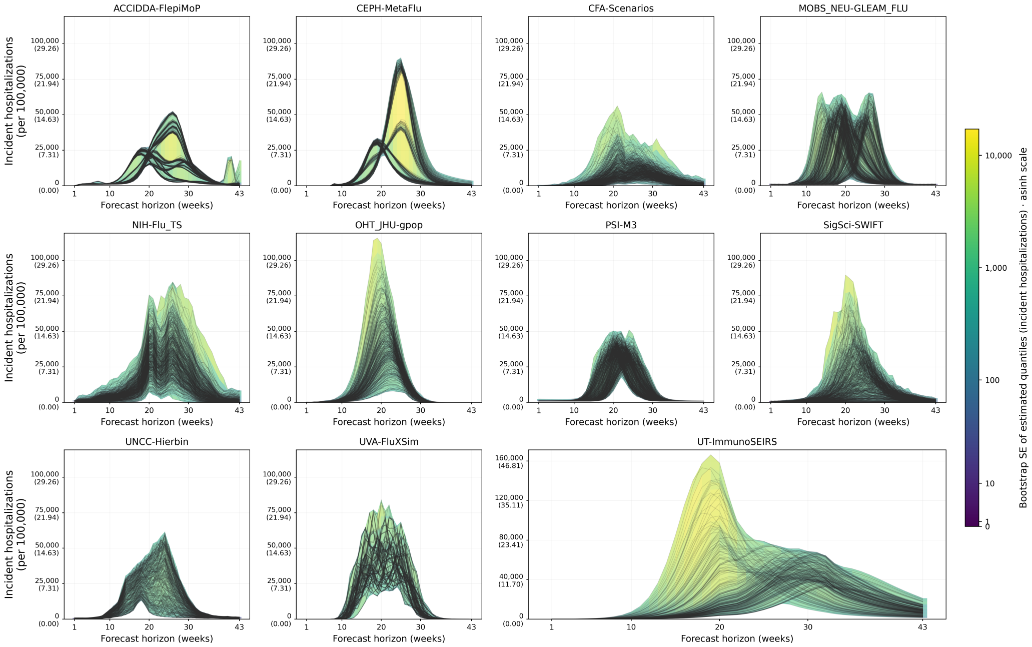

Figure 1: Full-submission predictive distributions and quantile standard errors across influenza models under Scenario B (35% lower vaccination coverage among people younger than 65 years). Figure conventions follow the main-text Scenario A figure.

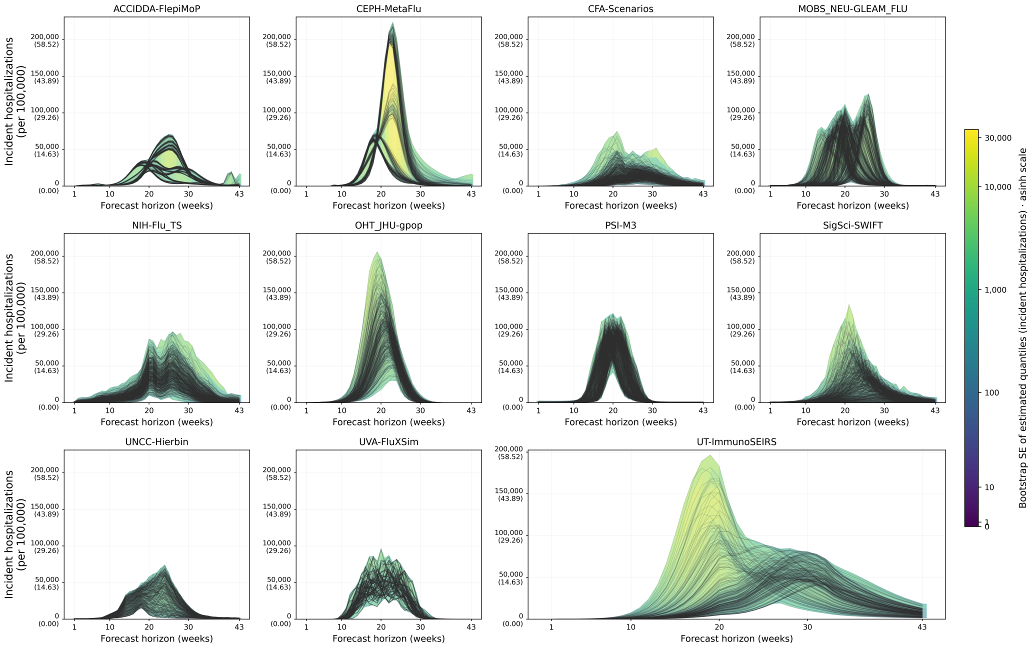

Figure 2: Full-submission predictive distributions and quantile standard errors across influenza models under Scenario C (no vaccination). Figure conventions follow the main-text Scenario A figure.

### 3. Sensitivity of the quantile-theory relationship to the sparsity bandwidth

We evaluated the classical quantile sampling relationship by estimating local quantile sparsity from the empirical distribution at each horizon using a centered finite difference. For a half-width $\delta$, we set $d(q, \delta) = \min\{\delta, q, 1 - q\}$ and calculated

$$\widehat{s}_{\delta}(h, q) = \frac{\widehat{Q}(h, q + d(q, \delta)) - \widehat{Q}(h, q - d(q, \delta))}{2d(q, \delta)}. \tag{2}$$

For each half-width $\delta$, the theory-derived standard error predictor was

$$\widehat{P}_{\delta}(h, q) = \widehat{s}_{\delta}(h, q) \sqrt{\frac{q(1 - q)}{N_{ms}}}. \tag{3}$$

We used $\delta = 0.04$ for the main comparison and evaluated the correspondence with quantile standard errors at 23 quantile levels ($q = 0.01$, 0.025,

$0.05, 0.10, \ldots, 0.95$, $0.975$, and $0.99$) across 43 horizons and all model–scenario pairs. The regression comparisons summarize empirical consistency with the quantile sampling relationship.

Table 1 reports the calibration of the theory-derived predictor (Equation 3) against the observed full-submission quantile standard error across all 32,637 model–scenario–horizon–quantile cells. The primary bandwidth, $\delta = 0.04$, had the highest $R^2$ among the evaluated values, with a fitted slope closest to the identity relationship. Adding absolute predictive magnitude at this bandwidth increased $R^2$ by only 0.00021.

Table 1: Sensitivity of the quantile-theory relationship to the finite-difference half-width $\delta$. $\Delta R^2$ is the increase from adding absolute predictive magnitude to a model already containing the theory-derived predictor.

| $\delta$ | $n$ | $R^2$ | Intercept | Slope | $\Delta R^2$ magnitude |
| ---: | ---: | ---: | ---: | ---: | ---: |
| 0.01 | 32,637 | 0.6430 | 170.1 | 0.640 | 0.08029 |
| 0.015 | 32,637 | 0.7480 | 97.5 | 0.817 | 0.03103 |
| 0.02 | 32,637 | 0.8651 | 82.0 | 0.815 | 0.01989 |
| 0.025 | 32,637 | 0.8762 | 51.5 | 0.872 | 0.00907 |
| 0.03 | 32,637 | 0.8792 | 32.6 | 0.920 | 0.00431 |
| 0.04 | 32,637 | 0.9099 | 9.9 | 0.953 | 0.00021 |
| 0.05 | 32,637 | 0.8959 | 1.8 | 0.944 | 0.00002 |

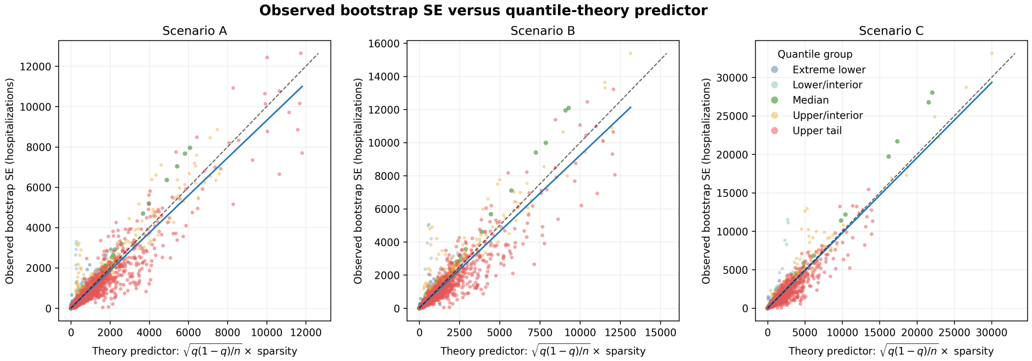

Figure 3: Observed full-submission quantile standard error versus the quantile-theory predictor across all 23 analyzed quantiles. Local quantile sparsity was estimated from the completed empirical trajectory distribution using a centered finite-difference neighborhood with $\delta = 0.04$, and the theory-derived predictor was $\widehat{s}(q)\sqrt{q(1-q)/N_{ms}}$. Points represent model–scenario–horizon–quantile cells and are grouped into five quantile regions for visualization: extreme lower (0.01–0.10), lower/interior (0.15–0.45), median (0.50), upper/interior (0.55–0.85), and upper tail (0.90–0.99). The dashed line denotes the identity relationship between predicted and observed standard error, and the solid line shows the empirical linear fit. Quantile standard error is expressed on the hospitalization scale. The vertical axes show quantile standard error as weekly U.S. national incident hospitalization counts; 1,000 incident hospitalizations corresponds to 0.293 per 100,000 population using the July 1, 2025 U.S. Census estimate.

### 4. Comparison of explanatory models

Table 2 summarizes ordinary least-squares comparisons at the primary bandwidth $\delta = 0.04$. Absolute predictive magnitude alone and local sparsity alone explained substantially less variation in quantile standard error than the theory-derived predictor. Adding magnitude after the theory-derived predictor produced little additional explained variation, including after adjustment for model, scenario, and quantile.

Table 2: Model comparison for quantile standard error at $\delta = 0.04$. $\Delta R^2$ is shown only for models that add absolute predictive magnitude to the corresponding theory-based model.

| Model | $R^2$ | $\Delta R^2$ from magnitude |
| --- | ---: | ---: |
| Absolute predictive magnitude | 0.3970 | – |
| Local quantile sparsity | 0.4733 | – |
| Theory-derived predictor | 0.9099 | – |
| Theory-derived predictor + magnitude | 0.9101 | 0.00021 |
| Theory-derived predictor + scenario + model | 0.9119 | – |
| Theory-derived predictor + magnitude + scenario + model | 0.9120 | 0.00010 |
| Theory-derived predictor + quantile + scenario + model | 0.9182 | – |
| Theory-derived predictor + magnitude + quantile + scenario + model | 0.9185 | 0.00032 |

### 5. Complete joint stopping sweep

The retrospective stopping evaluation examined 14 quantile-standard-error tolerances and four nested monitored quantile sets. Table 3 reports the complete grid. Each cell contains the median percentage of trajectories saved across 3,300 stopping experiments (100 stopping experiments for each of 33 model–scenario pairs), followed by the percentage of experiments in which the precision criterion was satisfied within the available trajectory budget. If an experiment never satisfied the criterion, we assigned the full submitted trajectory count and zero savings.

For downstream ensemble comparisons, we evaluated operating points targeting median trajectory savings of 25%, 50%, and 75% across stopping experiments. For each target, the operating point minimized absolute deviation from the target median savings; ties were resolved by higher criterion-met rate, then a higher maximum monitored quantile, then a lower tolerance. We report results for the operating point targeting 75% median savings, which yielded a tolerance of 7,500 hospitalizations and monitored quantiles through $q = 0.95$. Ensemble reconstructions used the stopped trajectory prefixes from each stopping experiment.

Table 3: Complete joint stopping sweep. Entries are median trajectory savings (%) / criterion-met rate (%).

| Tolerance | $q \leq 0.90$ | $q \leq 0.95$ | $q \leq 0.975$ | $q \leq 0.99$ |
|---:|:---:|:---:|:---:|:---:|
| 1,000 | 0.0 / 3.1 | 0.0 / 3.0 | 0.0 / 2.7 | 0.0 / 0.4 |
| 1,500 | 0.0 / 10.1 | 0.0 / 8.1 | 0.0 / 5.5 | 0.0 / 3.5 |
| 2,000 | 0.0 / 20.5 | 0.0 / 13.6 | 0.0 / 7.1 | 0.0 / 5.7 |
| 2,500 | 0.0 / 33.9 | 0.0 / 26.4 | 0.0 / 14.6 | 0.0 / 9.8 |
| 3,000 | 0.0 / 43.6 | 0.0 / 37.4 | 0.0 / 25.5 | 0.0 / 14.3 |
| 4,000 | 30.6 / 60.7 | 0.0 / 51.8 | 0.0 / 42.7 | 0.0 / 26.0 |
| 5,000 | 58.3 / 66.5 | 41.7 / 62.5 | 10.0 / 53.6 | 0.0 / 37.4 |
| 6,000 | 66.7 / 69.4 | 58.3 / 67.1 | 44.4 / 62.3 | 0.0 / 49.2 |
| 7,500 | 80.0 / 76.8 | 72.2 / 74.2 | 66.7 / 72.0 | 50.0 / 67.1 |
| 10,000 | 83.3 / 89.7 | 83.3 / 84.8 | 83.3 / 83.2 | 83.3 / 81.2 |
| 12,500 | 86.1 / 93.7 | 86.1 / 90.4 | 83.3 / 88.0 | 83.3 / 86.4 |
| 15,000 | 90.0 / 95.2 | 90.0 / 93.9 | 86.1 / 92.6 | 86.1 / 91.2 |
| 20,000 | 90.0 / 97.0 | 90.0 / 96.9 | 90.0 / 96.8 | 90.0 / 96.7 |
| 30,000 | 90.0 / 97.3 | 90.0 / 97.3 | 90.0 / 97.3 | 90.0 / 97.3 |

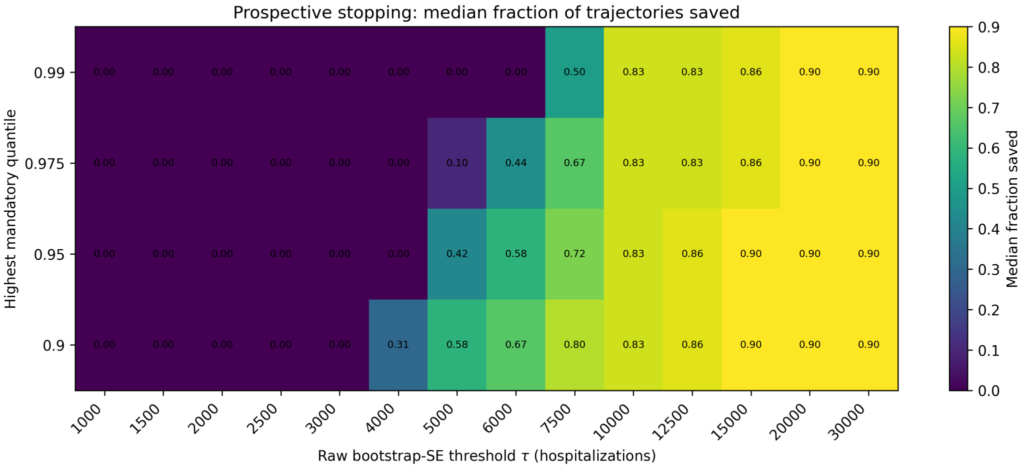

Figure 4: Joint adaptive stopping across 14 quantile standard error tolerances and four nested monitored quantile sets, pooling all 33 model–scenario pairs and 100 stopping experiments per pair. Color indicates the median fraction of trajectories saved.

### 6. Quantile sampling at empirical CDF plateaus

For each of four models (ACCIDDA-FlepiMoP, CEPH-MetaFlu, UT-ImmunoSEIRS, and PSI-M3) under three scenarios, we sampled up to $10^7$ trajectories independently with replacement from the empirical distribution of submitted trajectories, using 1,000 independent replicates per sample size. We estimated quantile standard errors across these replicates for the 23 monitored quantiles and 43 forecast horizons. The evaluated sample sizes were $n \in \{50, 100, 200, 400, 600, 1000, 2000, 5000, 10{,}000, 20{,}000, 50{,}000, 100{,}000, 250{,}000, 500{,}000, 10^6, 2{\times}10^6, 5{\times}10^6, 10^7\}$. Each replicate drew multinomial counts over the submitted trajectories with equal cell probabilities and calculated linearly interpolated quantiles from the resulting weighted order statistics.

Sample quantiles can oscillate between the endpoints of a nonunique population quantile interval (Ramachandramurty and Rao, 1973). For a discrete reference distribution with adjacent distinct support points $a < b$ and no probability mass in $(a, b)$, consider a quantile level $q$ satisfying $F(a) = q$, where $0 < q < 1$. At this CDF plateau, the empirical CDF $\widehat{F}_n(a)$ fluctuates around $q$. By the central limit theorem,

$$\Pr\{\widehat{F}_n(a) < q\} \to \frac{1}{2}.$$

Consequently, the empirical $q$-quantile approaches either $a$ or $b$, with asymptotic probabilities $1/2$ each. For an interpolated empirical quantile, interpolation across the gap occurs with vanishing probability as the sample size increases. Thus,

$$\widehat{Q}_n(q) \xrightarrow{d} \frac{1}{2}\delta_a + \frac{1}{2}\delta_b, \qquad \lim_{n\to\infty} \mathrm{SD}\{\widehat{Q}_n(q)\} = \frac{b-a}{2}. \tag{4}$$

Here $\delta_x$ denotes a point mass at $x$. In contrast, when $q$ does not coincide with the probability level of a CDF plateau, the empirical quantile converges to a single support point and its standard error tends to zero.

At $n = 10^7$, the largest observed quantile standard errors across the monitored quantiles and horizons in Scenario A were 537.2, 7,817.1, 5,787.4, and 455.2 incident hospitalizations for ACCIDDA-FlepiMoP, CEPH-MetaFlu, UT-ImmunoSEIRS, and PSI-M3, respectively. Their corresponding largest theoretical half-gap limits were 537.2, 7,826.5, 5,784.7, and 455.0. Across all scenarios and model–horizon–quantile cells with an exact CDF plateau boundary and predicted limit greater than 50 hospitalizations ($n = 1,636$ cells), observed and predicted standard errors at $10^7$ trajectories had a Pearson correlation greater than 0.99 and a mean absolute difference of 0.20 hospitalizations.

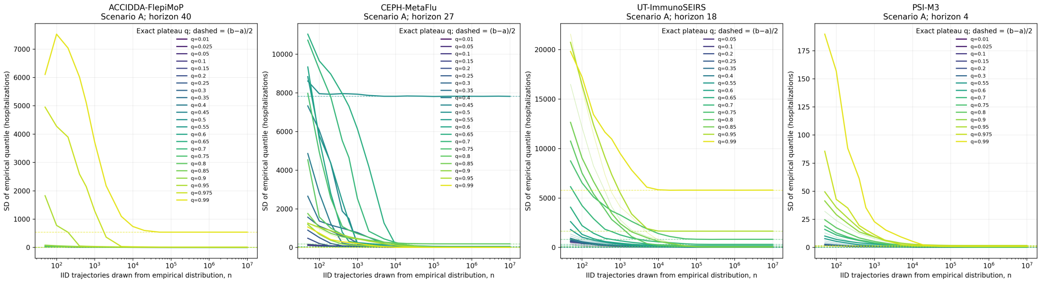

Figure 5: Quantile standard error across up to $10^7$ i.i.d. draws from the empirical trajectory distributions for Scenario A. Each curve shows the standard deviation of the empirical quantile across 1,000 independent replicates for one horizon. Dashed lines indicate theoretical limits $(b - a)/2$ where the monitored quantile coincides with an exact empirical CDF plateau. PSI-M3 provides a lower-uncertainty comparison.

### 7. Ensemble validation across vaccination scenarios

Stopped and full ensembles generally agreed, although occasional larger upper-interval deviations occurred for the untrimmed LOP, consistent with its sensitivity to outlying predictions discussed by Howerton et al. (2023).

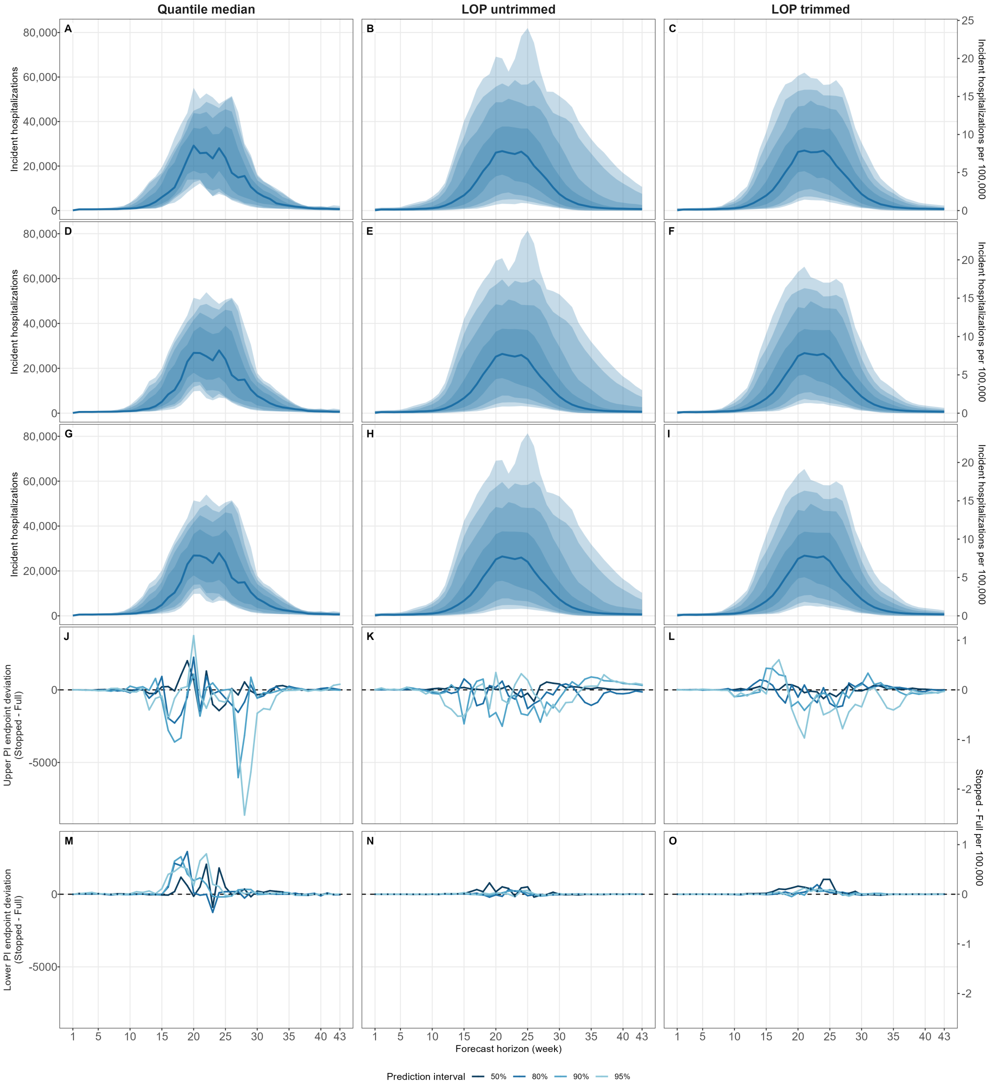

Figure 6: Ensemble comparison for one Scenario B stopping experiment (35% lower vaccination coverage among people younger than 65 years). Figure conventions follow the main-text Scenario A ensemble validation figure.

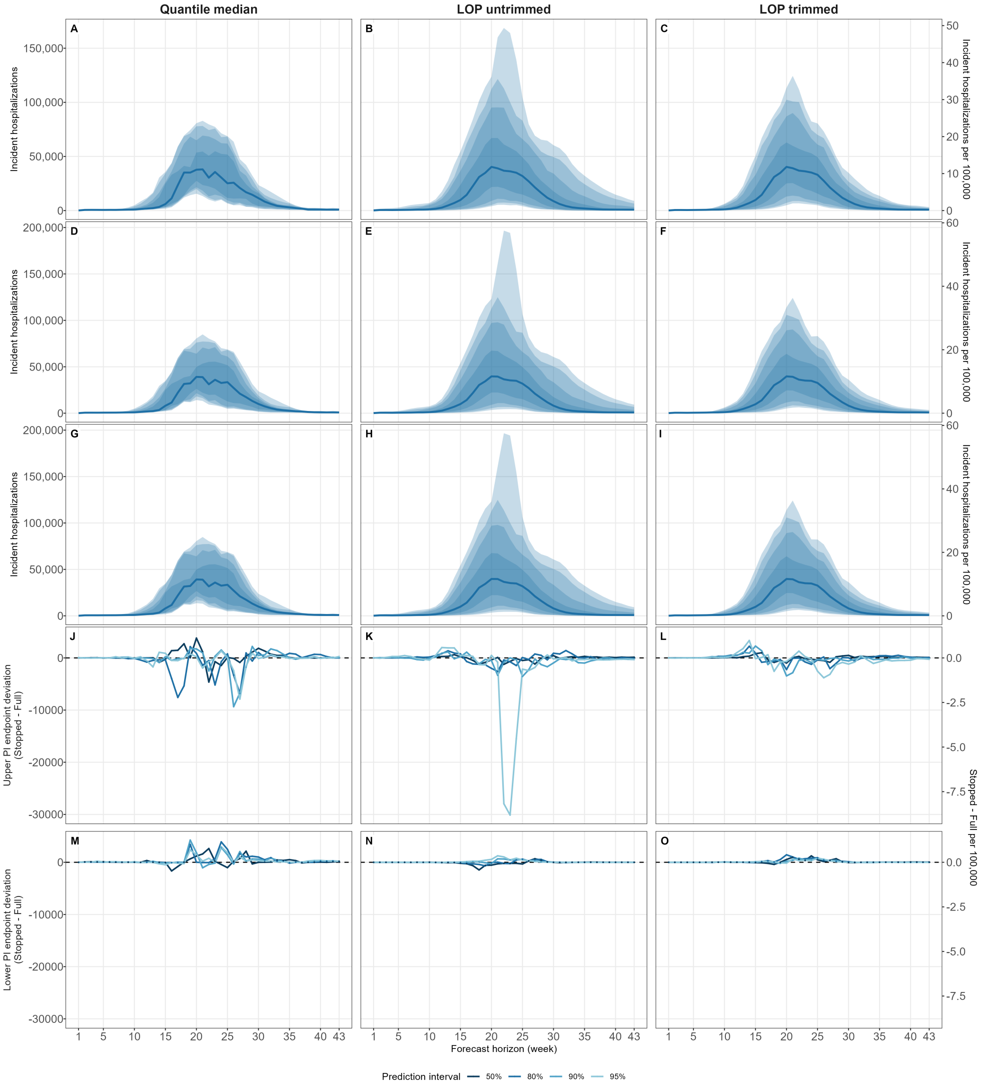

Figure 7: Ensemble comparison for one Scenario C stopping experiment (no vaccination). Figure conventions follow the main-text Scenario A ensemble validation figure.

### 8. A priori sample size calculation from the DKW inequality

For $n$ independent observations from a distribution with CDF $F$, let $\widehat{F}_n$ denote the empirical CDF. The Dvoretzky–Kiefer–Wolfowitz (DKW) inequality (Dvoretzky et al., 1956; Massart, 1990) bounds the probability that the maximum absolute CDF estimation error exceeds a tolerance $\epsilon$:

$$\Pr\left\{\sup_x |\widehat{F}_n(x) - F(x)| > \epsilon\right\} \leq 2\exp(-2n\epsilon^2). \tag{5}$$

We extended this bound to $J$ outcome distributions estimated from the same $n$ complete trajectories. Let $F_j$ and $\widehat{F}_{n,j}$ denote the true and empirical CDFs for outcome $j$, respectively. The simultaneous precision requirement is satisfied when every empirical CDF differs from its true CDF by at most $\epsilon$. Failure occurs if at least one CDF exceeds this tolerance.

The union bound states that the probability of at least one failure is no greater than the sum of the individual failure probabilities. Applying it to the $J$ DKW bounds gives

$$\begin{aligned}
\Pr&\left\{\max_{1\leq j\leq J}\sup_x |\widehat{F}_{n,j}(x) - F_j(x)| > \epsilon\right\} \\
&\leq \sum_{j=1}^{J} \Pr\left\{\sup_x |\widehat{F}_{n,j}(x) - F_j(x)| > \epsilon\right\} \\
&\leq 2J\exp(-2n\epsilon^2).
\end{aligned} \tag{6}$$

This bound requires independent complete trajectories, but allows dependence among outcomes or forecast horizons within each trajectory.

To ensure that all $J$ CDF errors are at most $\epsilon$ with probability at least $1 - \alpha$, we require $2J\exp(-2n\epsilon^2) \leq \alpha$. Solving for the minimum integer sample size gives

$$n \geq \left\lceil \frac{\ln(2J/\alpha)}{2\epsilon^2} \right\rceil. \tag{7}$$

At $\epsilon = 0.05$ and $\alpha = 0.05$, this gives 738 trajectories for $J = 1$, 1,491 for $J = 43$, and 1,710 for $J = 129$. The latter two requirements are approximately 2.02 and 2.32 times the single-CDF requirement, respectively.

These guarantees concern the underlying model–output CDFs. In our simulation study, we approximated these CDFs using 150,000 reference trajectories, so the errors measured against the reference CDFs also reflect uncertainty in the reference estimates.

### 9. Trajectory simulator and CDF-error evaluation

We used a synthetic epidemic-curve simulator rather than a mechanistic transmission model to directly control variation in epidemic timing, magnitude, and shape for this illustrative evaluation of CDF estimation precision.

We generated 43-week hospitalization trajectories from a four-component mixture with regime probabilities 0.83 (ordinary), 0.09 (high magnitude), 0.06 (delayed), and 0.02 (rare early peak). For each trajectory, the weekly rate followed a Gaussian-shaped epidemic curve with a random center, width, amplitude, background rate, and additive noise. The baseline center was normally distributed with mean 20 weeks and standard deviation 2.7 weeks, with regime-specific shifts of 1, 12, and $-10$ weeks. The baseline width was the larger of 2 weeks and a normal draw with mean 6 and standard deviation 1, with a multiplicative factor 0.6 for the rare-early-peak regime. The amplitude followed a lognormal distribution with log-scale mean $\log(0.46)$ and standard deviation 0.22, multiplied by 1.7, 0.85, and 1.3 in the three nonordinary regimes, respectively. The background rate was uniform on $[0.015, 0.05]$. Independent Gaussian terms with standard deviations 0.014 (shared across weeks of a trajectory) and 0.009 (week-specific) were added to the weekly curve. Specifically, with $t = 0, \ldots, 42$, the unscaled rate was

$$P_t = U + A \exp\left[-\frac{1}{2}\left(\frac{t - C}{W}\right)^2\right] + Z + E_t, \tag{8}$$

where $U \sim \text{Uniform}(0.015, 0.05)$, $Z \sim N(0, 0.014^2)$, and $E_t \overset{\text{iid}}{\sim} N(0, 0.009^2)$; $A$, $C$, and $W$ follow the regime-specific distributions above.

We clipped the synthetic epidemic curve $P_t$ to $[0, 2]$ and scaled it to a maximum of 160,000 weekly hospitalizations. We then converted hospitalization counts to rates per 100,000 using the U.S. population of 341,784,857:

$$R_t = \frac{100{,}000}{341{,}784{,}857} \left[80{,}000 \min\{2, \max\{0, P_t\}\}\right]. \tag{9}$$

The resulting weekly hospitalization rates ranged from 0 to approximately 46.81 per 100,000.

We generated 150,000 reference trajectories to approximate the population CDFs. We then generated 35 independent simulation replicates, each containing 10,000 trajectories, and evaluated 18 sample sizes from 50 to 10,000 using prefixes of each replicate. For each sample, we calculated peak magnitude (maximum weekly rate), peak timing (week of maximum rate), and cumulative burden (sum of weekly rates across 43 weeks). We measured maximum absolute CDF error relative to the corresponding reference CDF for each outcome and across all 43 weekly marginal hospitalization distributions. At each sample size, we reported the median and range of these errors across the 35 replicates. The reference CDFs approximate, rather than equal, the population CDFs.

### References

Dvoretzky, A., Kiefer, J., Wolfowitz, J., 1956. Asymptotic Minimax Character of the Sample Distribution Function and of the Classical Multinomial Estimator. The Annals of Mathematical Statistics 27, 642–669. URL: https://projecteuclid.org/journals/annals-of-mathematical-statistics/volume-27/issue-3/Asymptotic-Minimax-Character-of-the-Sample-Distribution-Function-and-of/10.1214/aoms/1177728174.full, doi:10.1214/aoms/1177728174.

Howerton, E., Runge, M.C., Bogich, T.L., Borchering, R.K., Inamine, H., Lessler, J., Mullany, L.C., Probert, W.J.M., Smith, C.P., Truelove, S., Viboud, C., Shea, K., 2023. Context-dependent representation of within- and between-model uncertainty: aggregating probabilistic predictions in infectious disease epidemiology. Journal of The Royal Society Interface 20, 20220659. URL: https://doi.org/10.1098/rsif.2022.0659, doi:10.1098/rsif.2022.0659.

Massart, P., 1990. The Tight Constant in the Dvoretzky-Kiefer-Wolfowitz Inequality. The Annals of Probability 18, 1269–1283. URL: https://projecteuclid.org/journals/annals-of-probability/volume-18/issue-3/The-Tight-Constant-in-the-Dvoretzky-Kiefer-Wolfowitz-Inequality/10.1214/aop/1176990746.full, doi:10.1214/aop/1176990746.

Ramachandramurty, P.V., Rao, M.S., 1973. Some Comments on Quantiles and Order Statistics. Canadian Mathematical Bulletin 16, 289–293. URL: https://www.cambridge.org/core/journals/canadian-mathematical-bulletin/article/some-comments-on-quantiles-and-order-statistics/3A8338A379B82569CF4B59D5347EDFE9, doi:10.4153/CMB-1973-048-1.

U.S. Census Bureau, 2025. NST-EST2025-POP: Annual Estimates of the Resident Population for the United States, Regions, States, District of Columbia, and Puerto Rico: April 1, 2020 to July 1, 2025. URL: https://www.census.gov/data/tables/time-series/demo/popest/2020s-national-total.html.
